# Tonsillectomy and Adenoidectomy in the Brazilian Public Health System, 2015-2025: Pandemic Collapse, Record Recovery, and Persistent Regional Inequality

**DOI:** 10.64898/2026.12.17.26370759

**Authors:** Marcio Antonio Souza Peichinho Filho, Marcela Ferreira de Castro

**Affiliations:** Medicine, Centro Universitário do Espírito Santo (UNESC), Colatina, BRA; Medicine, Universidade Vila Velha (UVV), Vila Velha, BRA

**Keywords:** tonsillectomy, adenoidectomy, covid-19, health services accessibility, healthcare disparities, brazil

## Abstract

**Introduction:** Nationwide data on tonsillectomy and adenoidectomy in the Brazilian Unified Health System (SUS) after the COVID-19 pandemic are lacking.

**Methods:** Ecological time-series study of all SUS admissions for adenoidectomy, tonsillectomy, or both, from 2015 to 2025 (Hospital Information System). Rates per 100,000 inhabitants were analyzed by Prais-Winsten regression adjusted for 2020-2021; costs were inflation-adjusted to December 2025.

**Results:** A total of 482,132 procedures were performed (67.3% combined). Volume was stable in 2015-2019, fell by 55.0% in 2020, and then rose by 39.2% per year, reaching a record 74,945 procedures in 2025 (64.1% above 2019). The 2022-2025 excess offset 92.9% of the 52,358 procedures not performed during the pandemic. The rate in the South was 5.7 times that of the North over the period and 8.6 times in 2025. The real mean cost per procedure fell from BRL 778 (2015) to BRL 455 (2023) and rose to BRL 1,191 in 2025. Mean stay was 0.71 days, and in-hospital mortality was 4.8 per 100,000 procedures. Of admissions for chronic tonsil and adenoid disease, 83.5% involved children under 15 years.

**Conclusions:** Tonsil surgery in the SUS recovered from the pandemic collapse to record levels, coinciding with national programs to reduce surgical queues, but regional inequality widened, with persistently low access in the North and Northeast.

## Introduction

Tonsillectomy, with or without adenoidectomy, is one of the most common surgical procedures performed in children. Its main indications are obstructive sleep-disordered breathing due to adenotonsillar hypertrophy and recurrent throat infection [1]. Randomized trials have shown benefits in symptoms, quality of life, and polysomnographic outcomes in children with obstructive sleep apnea [2] and a reduction in throat infections in severely affected children [3]. Nevertheless, rates of these procedures vary widely between and within countries, a pattern that has been attributed more to differences in clinical practice and access to care than to differences in disease frequency [4].

In Brazil, most children depend exclusively on the Unified Health System (Sistema Único de Saúde, SUS), in which elective surgery is subject to long waiting lists. The COVID-19 pandemic led to the suspension of elective procedures worldwide [5], and pediatric otolaryngology was among the most affected surgical areas [6]. A recent nationwide analysis showed that combined tonsillectomy and adenoidectomy was the most affected of the frequent SUS surgeries during the pandemic, with volume returning to pre-pandemic levels only in 2023 [7]. Since then, the Ministry of Health launched national programs to reduce surgical waiting lists in 2023 and to expand specialized care in 2025 [8,9]. Their effect on tonsil surgery, including whether the deficit accumulated during the pandemic has been cleared and whether regional inequalities have changed, remains unknown.

The objective of this study was to describe the temporal trends, regional distribution, costs, and safety indicators of tonsillectomy and adenoidectomy in the SUS from 2015 to 2025, with emphasis on the pandemic and post-pandemic periods.

## Materials & Methods

### Study design and data sources

This was an ecological time-series study of secondary, publicly available, aggregated data, reported according to the RECORD extension of the STROBE statement [10,11]. Data were obtained from the SUS Hospital Information System (SIH/SUS) through the TabNet platform of the Department of Informatics of the SUS (DATASUS) [12]. Each record corresponds to an approved Hospital Admission Authorization (Autorização de Internação Hospitalar, AIH) paid by the SUS in public or contracted private hospitals. The SIH/SUS has been widely used to describe the hospital burden of diseases and procedures in Brazil [13].

### Procedures and variables

We selected admissions whose principal procedure in the SUS procedure table (SIGTAP) was adenoidectomy (04.04.01.001-6), tonsillectomy (04.04.01.002-4), or tonsillectomy with adenoidectomy (04.04.01.003-2), using the module “Hospital procedures of the SUS by place of residence”. The study period comprised procedures performed from January 2015 to December 2025, analyzed by year of admission. To capture late submissions, processing files from January 2014 to October 2026 were included; data were extracted in December 2026 in blocks of processing years and summed by year of admission. Variables were the number of procedures by type, state and region of residence (North, Northeast, Southeast, South, and Central-West), amounts paid, length of stay, and in-hospital deaths. Because the procedure module does not include age or sex, the demographic profile was described using admissions with a principal diagnosis of chronic diseases of tonsils and adenoids (ICD-10 J35) from the morbidity module. Resident population estimates were obtained from the official estimates of the Interagency Network of Information for Health (RIPSA/IBGE) [12].

### Statistical analysis

Rates were calculated per 100,000 inhabitants for each year and region, and period rates were obtained by dividing the total number of procedures by the sum of annual populations. Age-specific rates of J35 admissions were calculated per 100,000 inhabitants of each age group. Temporal trends were analyzed with Prais-Winsten generalized linear regression, which corrects for first-order autocorrelation, using the base-10 logarithm of the rate as the dependent variable [14,15]. Because the COVID-19 pandemic caused an abrupt, temporary suspension of elective surgery [5], the main model included an indicator variable for 2020 and 2021. The annual percent change (APC) was calculated as (-1 + 10^b) × 100, where b is the coefficient for calendar year, with 95% confidence intervals (CI). Trends were classified as increasing, decreasing, or stationary when the APC differed significantly from zero (p<0.05). Separate unadjusted models were fitted for the pre-pandemic (2015-2019) and recovery (2021-2025) periods.

The pandemic deficit was estimated as the difference between the number of procedures in 2019 and in each of 2020 and 2021, and the recovery as the cumulative difference between 2022-2025 and the 2019 level. Costs, including hospital and professional services and federal and local complements, were adjusted to December 2025 values using the accumulated National Consumer Price Index (IPCA) [16]. In-hospital mortality was expressed per 100,000 procedures with an exact binomial 95% CI. Analyses were performed in Python (NumPy and SciPy).

### Ethical considerations

The study used exclusively public-domain, aggregated, and anonymized data. In accordance with Resolution No. 510/2016 of the Brazilian National Health Council, it was exempt from review by a research ethics committee, and informed consent was not applicable [17].

## Results

### Overall volume and trends

From 2015 to 2025, 482,132 adenotonsillar procedures were performed in the SUS, a mean of 43,830 per year and 21.02 per 100,000 inhabitants per year (Table 1). Tonsillectomy with adenoidectomy accounted for 67.3% (n=324,692), tonsillectomy alone for 17.6% (n=84,645), and adenoidectomy alone for 15.1% (n=72,795).

**Table 1.** Characteristics of tonsillectomy and adenoidectomy procedures in the Brazilian Unified Health System, 2015-2025.

| **Characteristic** | **Value** |
|---|---|
| **Procedures, 2015-2025** | 482,132 |
| Mean per year | 43,830 |
| Mean rate per 100,000 inhabitants per year | 21.02 |
| **Type of procedure, n (%)** |  |
| Tonsillectomy with adenoidectomy | 324,692 (67.3) |
| Tonsillectomy | 84,645 (17.6) |
| Adenoidectomy | 72,795 (15.1) |
| **Region of residence, n (%)** |  |
| North | 13,620 (2.8) |
| Northeast | 70,999 (14.7) |
| Southeast | 235,182 (48.8) |
| South | 128,906 (26.7) |
| Central-West | 33,425 (6.9) |
| **Outcomes** |  |
| Mean length of stay, days | 0.71 |
| In-hospital deaths, n (per 100,000 procedures) | 23 (4.8) |
| **Expenditure, BRL** |  |
| Total, nominal | 267,843,324 |
| Total, December 2025 values | 322,406,654 |
| **Admissions for chronic tonsil/adenoid disease (J35)** | 575,307 |
| Age 0-4 years, n (%) | 124,722 (21.7) |
| Age 5-9 years, n (%) | 264,291 (45.9) |
| Age 10-14 years, n (%) | 91,486 (15.9) |
| Age 15-19 years, n (%) | 30,637 (5.3) |
| Age ≥20 years, n (%) | 64,171 (11.2) |
| Male, % | 51.5 |

BRL: Brazilian reais; J35: International Classification of Diseases, 10th revision, code for chronic diseases of tonsils and adenoids. Data source: SIH/SUS (DATASUS).

Before the pandemic, the national rate remained stable at around 20 per 100,000 (APC 2015-2019, 1.21% (95% CI -4.93 to 7.73); p=0.585). In 2020, the number of procedures fell by 55.0%, from 45,659 to 20,526, and remained low in 2021 (18,434). From 2021 onward, volume increased steeply (APC 2021-2025, 39.21% (95% CI 15.77 to 67.39); p=0.011), surpassing the pre-pandemic level in 2023 and reaching a record of 74,945 procedures (35.12 per 100,000) in 2025, 64.1% above 2019 (Figure 1). In the pandemic-adjusted model for the whole period, the 2020-2021 indicator was associated with a 54.6% reduction in the expected rate (95% CI 40.8 to 65.3), and the overall APC was 4.77% (95% CI -1.28 to 11.18) (p=0.109). Tonsillectomy alone showed an increasing trend over the whole period (APC 3.97% (95% CI 2.24 to 5.74)).

**Figure 1:**
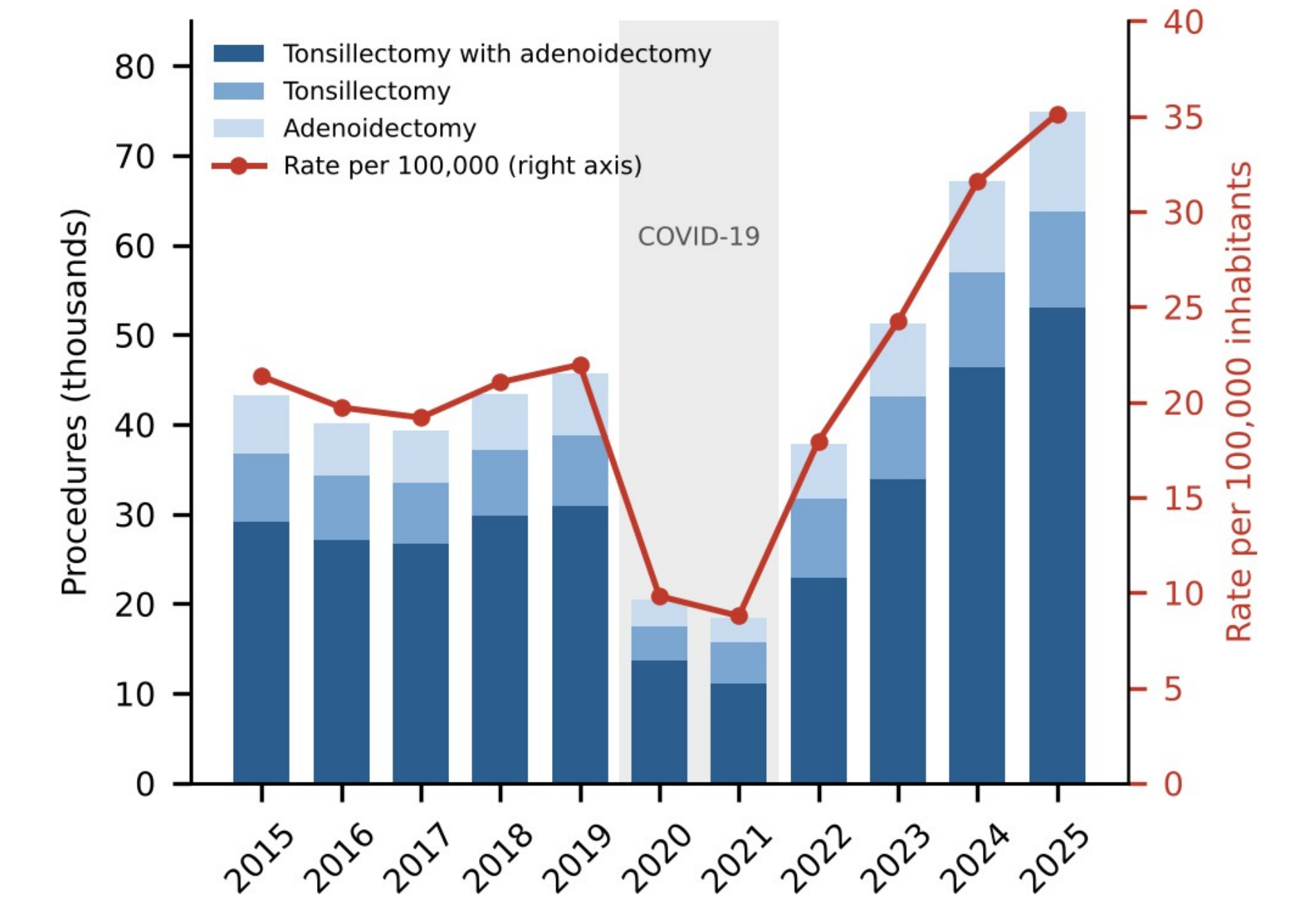
Number of procedures by type and national rate per 100,000 inhabitants, Brazilian Unified Health System, 2015-2025. The shaded area indicates the COVID-19 pandemic years (2020-2021). Data source: SIH/SUS and RIPSA/IBGE population estimates (DATASUS).

Compared with the 2019 level, 52,358 procedures were not performed in 2020-2021. Volume was still below the 2019 level in 2022 (-7,793), but exceeded it by 5,655 in 2023, 21,486 in 2024, and 29,286 in 2025. The net cumulative excess in 2022-2025 (48,634) corresponded to 92.9% of the pandemic deficit.

### Regional distribution

Rates differed markedly across regions (Table 2, Figure 2). The period rate was highest in the South (38.75 per 100,000), followed by the Southeast (24.44), Central-West (18.58), Northeast (11.45), and North (6.85), a 5.7-fold difference between the highest and lowest rates. The North accounted for 2.8% of procedures and 8.8% of the population, and the Northeast for 14.7% and 26.8%, respectively, whereas the South accounted for 26.7% of procedures and 14.7% of the population. Rates increased in the South (APC 8.58%), Northeast (6.61%), and North (4.35%), and were stationary in the Southeast and Central-West. Because growth was fastest in the South, the gap between the South and the North widened from 5.3-fold in 2015 to 8.6-fold in 2025 (79.3 vs. 9.2 per 100,000).

**Figure 2:**
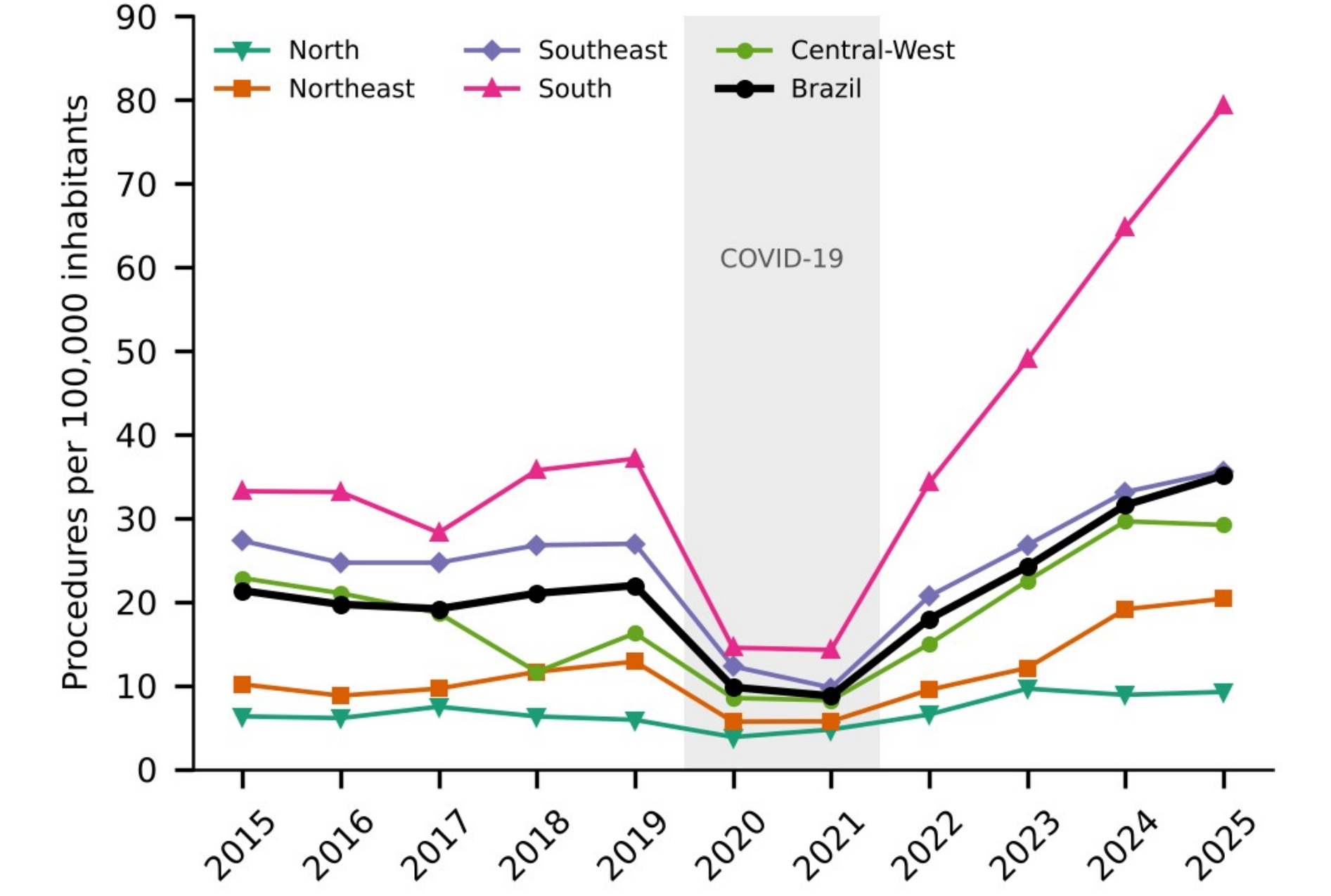
Rates of tonsillectomy and adenoidectomy per 100,000 inhabitants by region of residence, Brazil, 2015-2025. The shaded area indicates the COVID-19 pandemic years (2020-2021). Data source: SIH/SUS and RIPSA/IBGE population estimates (DATASUS).

**Table 2.** Number of procedures and rates per 100,000 inhabitants by year and region, and annual percent change (APC), Brazil, 2015-2025.

| **Year** | **n** | **Brazil** | **North** | **Northeast** | **Southeast** | **South** | **Central-West** |
|---|---|---|---|---|---|---|---|
| 2015 | 43,221 | 21.35 | 6.33 | 10.16 | 27.30 | 33.25 | 22.86 |
| 2016 | 40,196 | 19.72 | 6.12 | 8.80 | 24.70 | 33.14 | 21.05 |
| 2017 | 39,368 | 19.18 | 7.48 | 9.64 | 24.70 | 28.28 | 18.67 |
| 2018 | 43,458 | 21.04 | 6.32 | 11.65 | 26.79 | 35.75 | 11.63 |
| 2019 | 45,659 | 21.96 | 5.91 | 12.87 | 26.96 | 37.12 | 16.26 |
| 2020 | 20,526 | 9.81 | 3.86 | 5.70 | 12.31 | 14.53 | 8.52 |
| 2021 | 18,434 | 8.77 | 4.75 | 5.73 | 9.76 | 14.27 | 8.25 |
| 2022 | 37,866 | 17.96 | 6.55 | 9.50 | 20.69 | 34.24 | 14.97 |
| 2023 | 51,314 | 24.24 | 9.64 | 12.12 | 26.80 | 48.95 | 22.53 |
| 2024 | 67,145 | 31.59 | 8.90 | 19.13 | 33.14 | 64.69 | 29.65 |
| 2025 | 74,945 | 35.12 | 9.25 | 20.38 | 35.67 | 79.27 | 29.21 |
| **Period rate** | 482,132 | 21.02 | 6.85 | 11.45 | 24.44 | 38.75 | 18.58 |
| **APC (95% CI)** |  | 4.77 (-1.28 to 11.18) | 4.35 (2.13 to 6.62) | 6.61 (0.71 to 12.85) | 2.26 (-2.90 to 7.69) | 8.58 (1.88 to 15.72) | 3.04 (-5.63 to 12.51) |
| **Trend** |  | stationary | increasing | increasing | stationary | increasing | stationary |

APC estimated by Prais-Winsten regression of log10(rate) on calendar year, adjusted for an indicator of the COVID-19 pandemic years (2020-2021). CI: confidence interval. Data source: SIH/SUS and RIPSA/IBGE population estimates (DATASUS).

### Costs, length of stay, and mortality

Total SUS expenditure was BRL 267.8 million in nominal values, or BRL 322.4 million in December 2025 values (Table 3). The inflation-adjusted mean cost per procedure decreased steadily from BRL 778 in 2015 to BRL 455 in 2023 (APC 2015-2023, -6.05% (95% CI -7.35 to -4.72)), then rose to BRL 638 in 2024 and BRL 1,191 in 2025, an increase of 86.7% in one year (Figure 3). As a result, 2025 alone accounted for 27.7% of the inflation-adjusted expenditure of the 11-year period. The mean length of stay was 0.71 days and decreased over time (APC - 2.66% (95% CI -3.20 to -2.11)), from 0.82 days in 2015 to 0.63 days in 2025. There were 23 in-hospital deaths, corresponding to 4.8 deaths per 100,000 procedures (95% CI 3.0 to 7.2).

**Figure 3:**
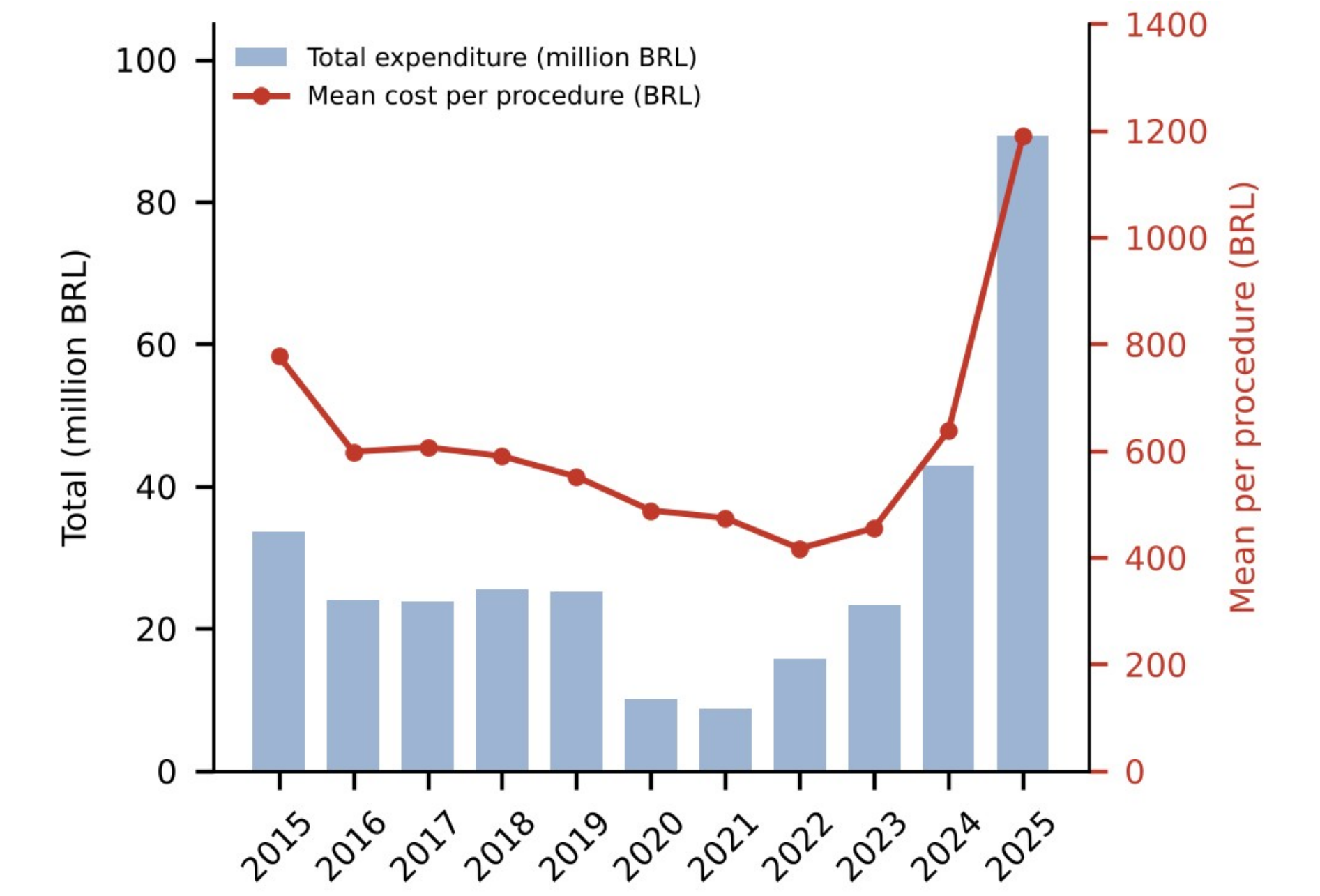
Total expenditure and mean cost per procedure, adjusted to December 2025 values, Brazilian Unified Health System, 2015-2025. Bars: total expenditure (million Brazilian reais, BRL); line: mean cost per procedure (BRL). Values adjusted by the National Consumer Price Index (IPCA). Data source: SIH/SUS (DATASUS).

**Table 3.** Expenditure and length of stay of tonsillectomy and adenoidectomy procedures in the Brazilian Unified Health System, 2015-2025.

| **Year** | **Procedures** | **Total, nominal (BRL)** | **Total, Dec/2025 (BRL)** | **Mean per procedure, Dec/2025 (BRL)** | **Mean length of stay (days)** |
|---|---|---|---|---|---|
| 2015 | 43,221 | 20,393,267 | 33,605,562 | 778 | 0.82 |
| 2016 | 40,196 | 15,513,528 | 24,051,520 | 598 | 0.79 |
| 2017 | 39,368 | 15,859,459 | 23,883,280 | 607 | 0.79 |
| 2018 | 43,458 | 17,665,316 | 25,641,233 | 590 | 0.74 |
| 2019 | 45,659 | 18,098,181 | 25,184,102 | 552 | 0.73 |
| 2020 | 20,526 | 7,529,963 | 10,025,014 | 488 | 0.69 |
| 2021 | 18,434 | 7,221,971 | 8,736,116 | 474 | 0.76 |
| 2022 | 37,866 | 13,807,984 | 15,788,770 | 417 | 0.66 |
| 2023 | 51,314 | 21,373,704 | 23,360,552 | 455 | 0.63 |
| 2024 | 67,145 | 41,092,850 | 42,843,405 | 638 | 0.65 |
| 2025 | 74,945 | 89,287,101 | 89,287,101 | 1,191 | 0.63 |
| **Total** | 482,132 | 267,843,324 | 322,406,654 | 669 | 0.71 |

Values adjusted by the accumulated National Consumer Price Index (IPCA) from December of each year to December 2025. BRL: Brazilian reais. Data source: SIH/SUS (DATASUS).

### Age and sex profile

There were 575,307 admissions with a principal diagnosis of chronic diseases of tonsils and adenoids (J35) in the period. Children under 15 years accounted for 83.5% and those under 20 years for 88.8%. Age-specific rates peaked at 5-9 years (164.8 per 100,000), followed by 0-4 years (80.7) and 10-14 years (55.4), and were below 10 per 100,000 from 20 years onward. The share of admissions at 5-9 years increased from 42.0% in 2015 to 52.0% in 2025. Males accounted for 51.5% of admissions (male-to-female rate ratio 1.11; 95% CI 1.11 to 1.12).

## Discussion

This nationwide study of nearly half a million procedures shows three main findings. First, tonsil surgery in the SUS was stable before the pandemic, collapsed by more than half in 2020-2021, and then rebounded to record levels, so that by 2025 the cumulative excess over the pre-pandemic level had offset more than 90% of the procedures not performed during the pandemic. Second, access was highly unequal: rates in the South were more than five times those in the North over the period, and this gap widened during the recovery. Third, the real cost per procedure eroded for almost a decade and then nearly doubled in 2025, coinciding with a new national reimbursement policy.

The magnitude of the pandemic decline is consistent with the worldwide suspension of elective surgery [5] and with reports from pediatric otolaryngology services, in which adenotonsillectomy volumes fell sharply in 2020 [6]. The previous Brazilian analysis, which ended in 2023, found that combined tonsillectomy with adenoidectomy was the most affected frequent surgery in the SUS and that the accumulated deficit had not yet been offset [7]. Our data extend this observation to 2025 and show that the subsequent growth was much faster than the pre-pandemic trend. This acceleration coincided with the National Program for the Reduction of Elective Surgery Queues, launched in 2023, which provided additional federal funding for elective procedures [8], and with the Agora Tem Especialistas program, launched in 2025, which raised SUS payments for specialized surgery [9]. Although an ecological design does not allow causal inference, the timing and the abrupt rise in the cost per procedure in 2024-2025 suggest that financial incentives contributed to the recovery. In addition, a rapid post-pandemic rebound in tonsil-related diagnoses and adenotonsillectomy has also been reported in the United States [6], suggesting that resurgent demand after the relaxation of social distancing contributed.

The wide regional variation in tonsil surgery is a classic example of practice variation in medicine and has been described between and within countries for decades [4]. In Brazil, however, this variation follows the distribution of specialized resources: otolaryngologists and surgical services are concentrated in the South and Southeast [18]. Because data were analyzed by place of residence, low rates in the North and Northeast are unlikely to be explained by patients traveling to other regions for surgery. Since obstructive sleep-disordered breathing and recurrent tonsillitis are common in children in all regions [1], these figures suggest substantial unmet surgical need in the North and Northeast rather than lower disease frequency. Importantly, the recovery period did not reduce this inequality; rather, the gap between the South and the North widened, indicating that national programs based on increased payments may preferentially expand surgery where installed capacity already exists.

The very short length of stay, below one day, and the low in-hospital mortality, 4.8 per 100,000 procedures, are consistent with the safety profile of tonsil surgery reported in population-based registries, such as the Swedish study that found a mortality rate of about one in 41,000 operations [19]. Because the SIH/SUS records only deaths during the index admission, deaths after discharge, mostly due to secondary hemorrhage, were not captured, and the true mortality may be higher. The age distribution of J35 admissions, with a peak at 5-9 years and male predominance, agrees with the epidemiology of adenotonsillar hypertrophy and with the target population of current guidelines [1,2].

The steady decline in the real cost per procedure until 2023 reflects the long-standing absence of inflation adjustment in the SUS procedure table. This erosion may have discouraged hospitals from performing elective surgery and contributed to waiting lists. The sharp increase in 2025 shows that reimbursement policy can quickly change the economics of these procedures; monitoring whether the higher payments translate into sustained volume and reduced inequality is a priority for health managers.

### Limitations

This study has the limitations inherent to secondary administrative data. First, the SIH/SUS covers only procedures funded by the SUS, so procedures performed through private health insurance, which covers about one-quarter of the population, were not included. Second, the data are aggregated, so indications, comorbidities, readmissions, and complications other than in-hospital death could not be analyzed. Third, the procedure module does not include age or sex, and the demographic profile was described using J35 admissions, which approximate but do not exactly match the surgical population. Fourth, procedures recorded as part of multiple surgeries in the same admission may have received a different principal procedure code and were not captured. Fifth, data for 2025 may still undergo small updates. Finally, as an ecological study, the associations between trends and health policies are temporal and do not establish causality.

## Conclusions

Tonsillectomy and adenoidectomy in the Brazilian public health system collapsed during the COVID-19 pandemic and then recovered to record levels, largely clearing the accumulated deficit by 2025. However, access remained highly unequal, with rates in the South more than five times those in the North and a widening gap during the recovery. Policies to expand pediatric otolaryngology care should include specific strategies for the North and Northeast, and future studies using individual-level data should assess indications, waiting times, and postoperative outcomes.

## Additional Information

### Disclosures

#### Human subjects

Consent for treatment and open access publication was not required for this study because it used only public, aggregated, and anonymized data. In accordance with Resolution No. 510/2016 of the Brazilian National Health Council, ethics committee review was not required.

#### Animal subjects

All authors have confirmed that this study did not involve animal subjects or tissue.

### Author Contributions

**Concept and design:** Marcio Antonio Souza Peichinho Filho. **Acquisition, analysis, or interpretation of data:** Marcio Antonio Souza Peichinho Filho, Marcela Ferreira de Castro. **Drafting of the manuscript:** Marcio Antonio Souza Peichinho Filho. **Critical review of the manuscript for important intellectual content:** Marcela Ferreira de Castro, Marcio Antonio Souza Peichinho Filho. **Supervision:** Marcio Antonio Souza Peichinho Filho.

## Acknowledgements

An AI-based assistant (Claude, Anthropic) was used to support data extraction from public databases, statistical programming, and English-language drafting. All data, analyses, references, and interpretations were verified by the authors, who take full responsibility for the content of this manuscript.

## Data Availability

All data analyzed in this study are publicly available from the Department of Informatics of the Brazilian Unified Health System (DATASUS/TabNet, http://tabnet.datasus.gov.br/). The extracted dataset and the analysis code are available from the corresponding author upon reasonable request.

